# Identifying predictors of response to IDH inhibitor therapy in IDH-mutant glioma using federated learning through the Cancer AI Alliance

**DOI:** 10.64898/2026.12.22.26371020

**Authors:** Fernanda Montoya, Benjamin Martin, Xuelu Liu, Yantong Cui, Brian M. Bot, Jeff Weaver, Resford Rouzer, Srinivasan Yegnasubramanian, Cancer AI Alliance (CAIA) Group, Sara J. Hardy, Rifaquat Rahman, Karisa C. Schreck, Jiayi Tong

## Abstract

**PURPOSE:** Mutant isocitrate dehydrogenase inhibitors (IDHi) are a promising targeted treatment strategy for patients with low-grade IDH-mutant glioma, but their optimal use in routine practice remains uncertain, particularly among patients who received prior tumor-directed therapy or were not represented in the INDIGO trial. Single-institution studies are limited by the rarity of these tumors and small sample sizes. We conducted a multi-site proof-of-concept observational study within the Cancer AI Alliance (CAIA) to identify patient-specific predictors of real-world IDHi treatment persistence and conversion to next-line therapy through a federated learning framework.

**METHODS:** We identified 407 patients with a glioma diagnosis who received IDHi (ivosidenib or vorasidenib) across three institutions using locally governed data harmonized to the Observational Medical Outcomes Partnership Common Data Model. Baseline demographics, treatment characteristics, and early on-treatment laboratory measurements were derived locally. Site-specific Cox proportional hazards models were fitted, and privacy-preserving federated Cox regression was implemented through the CAIA federated learning platform by exchanging only aggregate risk-set and derivative summaries.

**RESULTS:** The primary outcome was time on IDHi therapy to next-line therapy (including chemotherapy, radiation, and surgery) or death. A total of 115 (28.3%) patients experienced the outcome of interest. The estimated probabilities of remaining free of next-line therapy or death at 12 and 18 months following IDHi initiation were 86.5% (95% CI, 82.6-89.6) and 68.0% (95% CI, 61.8-73.4), respectively. We found that abnormal ALT/AST lab values (HR, 1.64; 95% CI, 1.02-2.65) and prior treatment (HR, 2.32; 95% CI, 1.56-3.47) were associated with increased hazard of the event. Other patient characteristics, including age, sex, and body mass index, were not significantly associated with the outcome.

**CONCLUSION:** This proof-of-concept study demonstrates the feasibility of federated survival analysis for a clinically novel question in IDH-mutant glioma and provides a scalable framework for adding institutions to improve statistical power without centralizing patient-level data.

## 1. INTRODUCTION

Isocitrate dehydrogenase (IDH)-mutant gliomas are molecularly and clinically distinct diffuse gliomas, encompassing IDH-mutant astrocytoma and oligodendroglioma.^1,2^ Mutant IDH1/2 enzymes produce the oncometabolite D-2-hydroxyglutarate (2-HG), providing a therapeutically actionable, tumor-defining alteration.^3^ Mutant IDH inhibitors (IDHi) suppress 2-HG production and have demonstrated antitumor activity in IDH-mutant glioma.^4,5^ In the phase 3 INDIGO trial, vorasidenib significantly prolonged progression-free survival, delayed time to subsequent anticancer intervention, and decreased seizures among patients with grade 2 IDH-mutant glioma who had undergone surgery alone.^6^ These findings led to regulatory approval of vorasidenib for patients with grade 2 IDH1/2-mutant astrocytoma or oligodendroglioma following surgery.^7^ Notably, the INDIGO population was selected for nonenhancing disease and excluded patients who had received prior radiation therapy or systemic anticancer therapy or who required immediate chemoradiation.

As IDHi enter routine clinical practice, substantial uncertainty remains regarding treatment patterns, tolerability, and outcomes in patients who differ from the trial population by tumor grade or histology, contrast enhancement, prior treatment, comorbidities, laboratory characteristics, and health care utilization.^8^ Early-phase studies of ivosidenib and vorasidenib suggested substantially more limited disease control in enhancing than in nonenhancing glioma but were not designed to define the benefit of IDHi across these clinically heterogeneous populations.^9,10,11^ Real-world use may therefore extend beyond approved indications and across different stages of disease. Understanding which patients derive durable benefit from IDHi, which require subsequent conversion to next-line therapy, and which baseline characteristics are associated with these outcomes is essential to translate trial evidence into routine clinical practice.^7^

Electronic health record (EHR) data provide an important complement to randomized trials by capturing broader patient populations, longitudinal treatment histories, laboratory measurements, and subsequent clinical care.^12,13^ However, the rarity of IDH-mutant glioma and the recent introduction of IDH-targeted therapy mean that even major cancer centers may observe relatively few treated patients and outcome events. Single-institution analyses may therefore have limited precision and unstable multivariable estimates. Multi-institutional EHR analyses can increase sample size and event counts, improve statistical precision, and capture greater variation in patient populations and clinical practice, which is particularly important for rare cancers and newly introduced therapies.^14,15^

Multi-institutional EHR analyses are difficult to implement because patient-level EHR data cannot routinely be pooled across institutions due to governance, regulatory, security, and data-use constraints.^16^ Federated analysis provides an alternative in which harmonized analytic code is executed within each institution’s governed environment, and only prespecified summary-level statistics or intermediate results are exchanged, allowing sensitive patient-level EHR data to remain under local control. Prior studies have demonstrated the feasibility of federated learning across health systems, although limited applications have focused on longitudinal oncology outcomes.^15,17,18,19^

The Cancer AI Alliance (CAIA) is an alliance of four National Cancer Institute (NCI)-designated cancer centers, supported financially and technologically by industry partners.^20^ Its mission is to help researchers and clinicians identify patterns across participating centers’ clinical data and train AI models on diverse, cross-institutional data while protecting patient privacy and meeting regulatory and ethical standards. CAIA uses federated learning, in which individual clinical data remain within institutional firewalls, centers retain control of their data, and only model codes and summaries are exchanged.^21^ By combining insights from smaller patient populations, this approach may support more robust and equitable models and accelerate research on rare cancers.

This study represents an early application of this framework to federated real-world statistical inference in neuro-oncology. We used the CAIA infrastructure to conduct federated survival analysis for patients with IDH-mutant glioma receiving IDHi therapy, addressing both a clinical evidence gap and the methodological question of whether interpretable multivariable time-to-event analyses can be conducted across institutions without transferring patient-level EHR data. Our primary objective was to identify baseline patient, prior treatment, and laboratory characteristics associated with time to conversion to next-line therapy or death among patients with IDH-mutant glioma initiating ivosidenib or vorasidenib. We further investigated the feasibility and statistical advantages of multi-institutional, privacy-preserving survival analysis by implementing a three-site federated Cox regression workflow through the CAIA platform and benchmarking its performance against institution-specific analyses. We hypothesized that prior treatment, baseline laboratory measurements, and patient characteristics would be associated with conversion to next-line therapy or death and IDHi persistence. Importantly, we hypothesized that federated analysis would leverage information across institutions to yield more stable and precise estimates than individual-site analyses, while preserving data sovereignty and eliminating the need to share patient-level data. Together, this evaluation aimed to demonstrate the potential of federated learning to overcome institutional data silos and strengthen real-world evidence generation for treatment decisions in oncology.

## 2. METHODS

### 2.1 Ethics, governance, and reporting framework

This study used retrospectively collected EHR data under institution-specific governance and institutional review board oversight. Each site retained custody of its patient-level data, executed approved code locally, and released only permitted aggregate outputs through the federated workflow. The study is reported in accordance with the STROBE reporting guideline and was approved by the institutional review boards of Johns Hopkins University, Dana-Farber Cancer Institute, and Fred Hutchinson Cancer Center.

All analyses used de-identified EHR data that each institution had transformed to the Observational Medical Outcomes Partnership (OMOP) Common Data Model (CDM)^22^. Before the data were made available for research, each site de-identified them according to the HIPAA Privacy Rule Safe Harbor method (45 CFR §164.514(b)(2)), removing direct identifiers such as names, medical record numbers, addresses, and contact information. Dates were shifted by a random, patient-specific offset, which preserves the intervals between clinical events needed for time-to-event analysis.

### 2.2 Databases

#### Johns Hopkins University and Medicine

Johns Hopkins University and Medicine (Johns Hopkins) served as the lead site for this multi-institutional study, providing scientific and methodological leadership throughout the research process. The Johns Hopkins team was responsible for formulating the scientific questions, developing the study design, defining the study cohorts and eligibility criteria, specifying clinical outcomes and covariates, and establishing standardized data preprocessing and analysis protocols across participating institutions. Johns Hopkins also led the development and implementation of statistical models, coordinated the federated analysis workflow, and oversaw the interpretation and validation of study findings.

The Johns Hopkins analytic data source consisted of safe-harbor de-identified EHR-derived clinical data mapped to the OMOP CDM and maintained within the institution’s governed Databricks environment. Relevant OMOP domains included person, observation, condition occurrence, drug exposure, procedure occurrence, measurement, visit occurrence, and death. These standardized data structures supported reproducible cohort construction, harmonized variable definitions, and consistent analytical procedures across participating sites. OMOP data coverage at Johns Hopkins spanned July 2016 to July 2026. The last data refresh used at Johns Hopkins was July 21, 2026.

#### Dana-Farber Cancer Institute

The Dana-Farber Cancer Institute (Dana-Farber) analytic data source used the same prespecified phenotype and variable definitions against its locally governed OMOP-aligned and safe-harbor de-identified data. Dana-Farber was known to have differences in data coverage for radiation, stereotactic radiosurgery, and surgery, meaning not all procedures may have been captured in our data source. Data coverage at Dana-Farber spanned from January 2016 to June 2026. The last data refresh used at Dana-Farber was July 15, 2026.

#### Fred Hutchinson Cancer Center

The Fred Hutchinson Cancer Center (Fred Hutch) analytic data source used the same prespecified phenotype and variable definitions against its locally governed OMOP-aligned and safe-harbor de-identified data. Fred Hutch had documented differences in data coverage for radiation, meaning radiation procedures may not have been fully captured by our data source. Data coverage at Fred Hutch spanned from January 2016 to July 2026. The last data refresh used at Fred Hutch was July 23, 2026.

#### Cross-site harmonization

A shared data dictionary, OMOP concept sets, code version, and output schema were distributed to all sites. Common definitions were used wherever possible and any site-specific deviations were logged before model execution.

### 2.3 Study design

We designed a retrospective, three-center cohort study of patients with glioma initiating an IDH inhibitor. Time zero (the index date) was the first qualifying exposure to ivosidenib or vorasidenib during the study period; follow-up prescriptions switching from one IDHi to another were not recorded. Patients were followed from the index date until the outcome of interest, death, loss of observable follow-up, the end of the local data period, or an outcome-specific censoring event.

The three-site implementation was prespecified as a proof of concept. The clinical analysis estimated associations between baseline predictors and time-to-event outcomes, while the technical analysis assessed whether the federated workflow could execute the same prespecified Cox model across all institutions without centralizing individual-level records. The full federated workflow is detailed in **Figure 1**.

**Figure 1.**
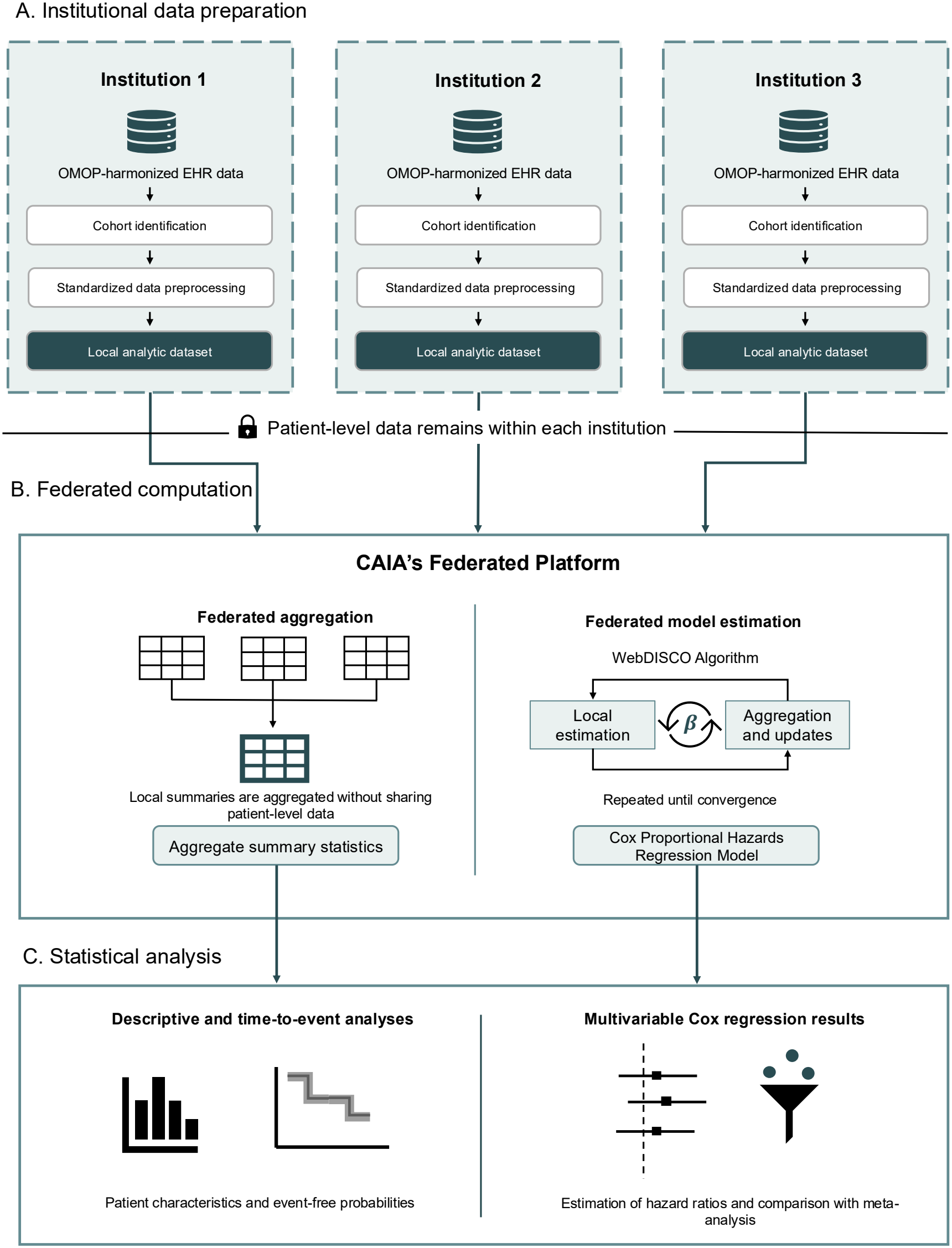
Multisite study design and federated analysis workflow. (A) Patient cohorts were identified from OMOP-harmonized and safe-harbor de-identified EHR databases across the three participating institutions. Standardized cohort identification and data preprocessing were performed locally to identify institution-specific analytic datasets. (B) Federated computation was performed to enable the calculation of aggregate summary statistics, time-to-event analyses, and Cox proportional hazards (PH) models without centralizing individual patient-level data. (C) Statistical analyses included summaries of patient demographic and clinical characteristics, estimation of the probability of remaining free from next-line therapy or death following IDH inhibitor initiation, and multivariable Cox PH regression. Estimates of federated hazard ratios and their corresponding 95% confidence intervals were compared with meta-analytic estimates of institution-specific Cox PH regression results.

#### Inclusion and exclusion criteria

Inclusion into the cohort relied on a qualifying diagnosis of malignant neoplasm of the brain and documented exposure to one of the IDH inhibitors of interest, ivosidenib or vorasidenib, identified through ATLAS.^23^ Subsequent data preprocessing of the cohort led to further exclusions based on multiple records and invalid follow-up durations. The cohort selection process and associated inclusion and exclusion criteria is detailed in the cohort flow diagram (**Figure 2**), with the corresponding concept sets provided in **Appendix Table A2**.

**Figure 2.**
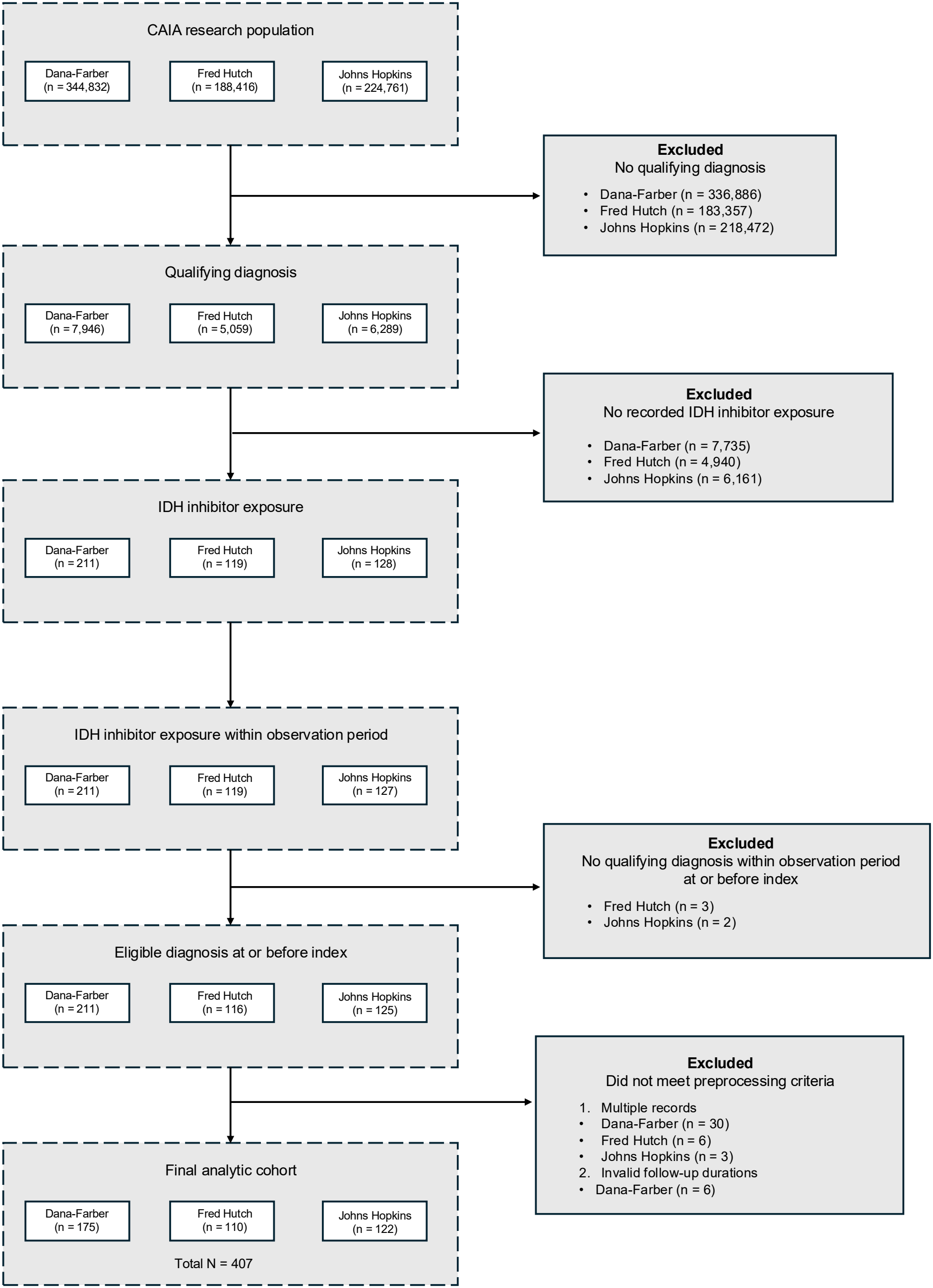
Cohort selection and analysis populations across participating institutions. Patients were identified from the CAIA research population based on a qualifying diagnosis and documented IDHi exposure. Eligibility required a qualifying diagnosis on or before IDHi initiation within the same observation period. The final analytic cohort was determined following data preprocessing and quality checks.

### 2.4 Data extraction from Databricks and OMOP

At Johns Hopkins Medicine (JHM), clinical data originating from the electronic medical record were transformed into the OMOP CDM. The transformation process mapped local clinical data to standardized OMOP tables, domains, and vocabulary concepts, including patient demographics, diagnoses, medications, procedures, laboratory measurements, encounters, and mortality. This standardization supported consistent cohort definitions and reproducible analyses across participating institutions.

The standardized and safe-harbor de-identified JHM OMOP data were maintained in a governed Microsoft Azure Databricks environment. Databricks provided scalable, distributed computing and Spark SQL capabilities for data transformation, quality assessment, cohort construction, and analysis. Access to the environment and data was restricted to authorized personnel under institutional security and governance controls.

A version-controlled Spark SQL pipeline was executed within each site’s Databricks workspace. The available cohort query defines drug and disease concept sets, identifies qualifying drug-exposure events, links prior glioma diagnoses within the observation period, and constructs a treatment cohort anchored on the first eligible exposure. Prespecified queries then derived baseline covariates and follow-up outcomes from OMOP tables without exporting row-level records from the local environment.

Concept sets were generated and reviewed using OMOP-compatible standard and source concepts. Concept set identifiers and descendants are provided in **Appendix Table A3**.

### 2.5 Variables and endpoints

#### Primary endpoint

The primary endpoint was defined as a composite endpoint for time from IDHi initiation to the first next-line therapy event, defined as post-index radiation therapy, chemotherapy, stereotactic radiosurgery, surgery (biopsy or craniotomy) or death. This composite endpoint was used to ensure an adequate number of events for analysis. Patients without an event were censored at the last date on which outcome ascertainment is considered reliable.

#### Predictors

Predictors included age, sex, prior surgery/biopsy, radiation, chemotherapy, stereotactic radiosurgery, and abnormal aspartate aminotransferase (AST) and/or alanine aminotransferase (ALT) laboratory values. Laboratory values were assessed between 2 weeks and 4 months following IDHi initiation, with abnormality identified with sex-specific thresholds. AST values greater than 48 U/L in males or 43 U/L in females and ALT values greater than 55 U/L in males or 45 U/L in females were classified as abnormal. Patients with at least one abnormal AST or ALT measurement in this window were classified as having an abnormal laboratory value. Predictor coding, reference levels, transformations, and assessment windows were standardized across sites.

### 2.6 Data preprocessing and descriptive analysis

#### Data quality and harmonization

Each site generated a standardized quality-control report containing cohort counts, event counts, follow-up distributions, variable ranges, and missingness. Continuous laboratory values were converted to common units before applying clinical thresholds or summary functions. Implausible values were handled using prespecified rules, with site-specific exceptions documented. Patients with multiple records of cohort entry and exit were excluded from the final analytic cohort as this indicated multiple IDHi exposures after a qualifying event, which introduced ambiguity concerning true conversion to next-line therapy. These exclusions ensured that each patient contributed a single cohort episode to the final analysis.

#### Summary of cohorts

Characteristics were summarized separately by site and for the aggregate cohort using privacy-permitted counts, sums, and distributional summaries. Continuous variables were reported as mean (standard deviation), as appropriate, and categorical variables were reported as counts and percentages.

#### Missing data

Missingness was reported by variable and site. Missingness in the primary analysis variables was assessed and handled with multiple imputation. The multiple imputation strategy was performed locally using a common imputation coding and did not require transfer of patient-level data. Local imputation was completed five times using the same variable set and model specification at all sites, followed by repetition of the federated estimator within each imputed dataset and combination of estimates using prespecified Rubin’s rules.^24^

### 2.7 Statistical analysis

Associations between patient characteristics and time to next-line therapy or death were evaluated using Cox proportional hazards regression, with a common model specification across the three sites. The primary parameters of interest were regression coefficients and their corresponding hazard ratios (HRs) and 95% confidence intervals (CIs). Tied event times were handled using the Breslow approximation.

We first fitted the prespecified Cox proportional hazards model independently at each participating site using local patient-level data. Site-specific regression coefficients were combined using an inverse-variance-weighted fixed-effect meta-analysis approach to enable evidence synthesis across the institutions without sharing patient-level data. Additionally, we implemented a federated Cox regression approach based on Web-based Distributed Cox Regression (WebDISCO).^18^ Unlike conventional meta-analysis, WebDISCO jointly estimates a Cox regression model through iterative exchange of aggregate statistical information across participating institutions without transferring individual-level patient records.

We compared institution-specific regression, inverse-variance-weighted meta-analysis, and federated Cox regression with respect to coefficient estimates, standard errors, and confidence interval widths. These comparisons were intended to assess the feasibility and potential statistical advantages of federated estimation for multi-institutional oncology research.

### 2.8 Implementation of Federated Analysis

Federated training and analysis across the three participating institutions were performed on the Rhino Federated Computing Platform (Rhino Federated Computing, Boston, MA, USA; October 2026 release), which executes containerized analysis code locally at each participating institution against data that never leaves that institution’s environment, and returns only model parameters and pre-specified aggregate results. Federated learning was implemented with NVIDIA FLARE (the platform supports v2.2-2.8).^25^ Analyses were submitted through the rhino-health Python SDK v2.2.1 (Python >= 3.10).^26^ Aggregate outputs were distributed to the lead site with a k-anonymity threshold and added calibrated noise to statistics computed with fewer than k unique values.^27^

Johns Hopkins coordinated the harmonization of cohort definitions, standardization of analytic protocols, and model execution. Institution-specific and federated Cox regression analyses were conducted using the WebDISCO algorithm integrated on the Rhino SDK, with patient-level data retained within each institution’s secure computing environment. The SDK’s k-anonymization threshold was set to k = 10, with a sensitivity analysis of federated estimates performed at k = 5 (**Appendix Figure 1A**).

## 3. RESULTS

### 3.1 Study cohort

Across Johns Hopkins, Dana-Farber, and Fred Hutch, patients with glioma and qualifying ivosidenib or vorasidenib exposure were initially identified. After applying observation, diagnosis, follow-up, and data-completeness criteria, 407 patients comprised the primary analysis cohort: 122 from Johns Hopkins, 175 from Dana-Farber, and 110 from Fred Hutch. From the total cohort, 115 (28.3%) experienced the outcome of interest.

### 3.2 Baseline characteristics

The cohort had a mean age of 43.3 years and 44.2% were female. 55% of patients received ivosidenib, while 45% received vorasidenib (**Table 1**). Only the first recorded IDHi use was considered in patients where more than one IDHi was recorded. Of those patients who experienced prior treatment, 120 (29.5%) patients experienced chemotherapy, 121 (29.7%) experienced a surgery, and less than 5% of patients experienced radiation prior to treatment based on the OMOP data. Prior surgery and radiation were not captured consistently across the institutions in OMOP data.

**Table 1.** Study population patient characteristics, overall and by institution. Patients with other racial identities or missing race information were grouped to comply with data privacy requirements related to small cell counts. Abbreviations: SD, standard deviation; IDHi, IDH inhibitor; BMI, body mass index.

| **Patient Characteristic** | **Overall** | **Dana-Farber Cancer Institute** | **Fred Hutchinson Cancer Center** | **Johns Hopkins Medicine** |
|---|---|---|---|---|
| **Sample Size** | N = 407 | N = 175 | N = 110 | N = 122 |
| **Baseline Age, years, mean (SD)** | 43.3 (11.9) | 43.5 (11.8) | 42.8 (13.2) | 43.6 (11.1) |
| **Sex, No. (%)** |  |  |  |  |
| **Male** | 227 (55.8) | 98 (56.0) | 57 (51.8) | 72 (59.0) |
| **Female** | 180 (44.2) | 77 (44.0) | 53 (48.2) | 50 (41.0) |
| **Race, No. (%)** |  |  |  |  |
| **White** | 344 (84.5) | 151 (86.3) | 89 (80.9) | 104 (85.2) |
| **Other or Missing** | 63 (15.5) | 24 (13.7) | 21 (19.1) | 18 (14.8) |
| **IDHi Drug Type, No. (%)** |  |  |  |  |
| **Ivosidenib** | 224 (55.0) | 118 (67.4) | 39 (35.5) | 67 (54.9) |
| **Vorasidenib** | 183 (45.0) | 57 (32.6) | 71 (64.5) | 55 (45.1) |
| **Baseline BMI, mean (SD)** | 27.9 (6.0) | 27.9 (5.8) | 27.9 (6.2) | 27.6 (6.0) |
| **Available laboratory values, No. (%)** | 282 (69.3) | 154 (88.0) | 48 (43.6) | 80 (65.6) |

A total of 115 (28.3%) patients experienced the composite outcome of next-line therapy or death after index, signifying the end of IDHi therapy. Among these patients, chemotherapy (most commonly temozolomide, lomustine, and/or procarbazine) and death were the most frequently recorded event types, while surgery and radiation were less commonly recorded. Missingness was greatest for abnormal lab values and BMI, while age and sex were fully observed across the analytic cohorts. The prior treatment indicator was derived for all patients from their available treatment records.

### 3.3 Local site results

#### Johns Hopkins

At Johns Hopkins, 122 patients and 28 events were analyzed. In the prespecified adjusted model, all predictors were not statistically significantly associated with the outcome of next-line treatment or death.

#### Dana-Farber

At Dana-Farber, 175 patients and 54 events were analyzed. Abnormal ALT or AST lab value within 2 weeks to 4 months after treatment initiation was associated with higher hazard of conversion to next-line therapy (HR, 2.69; 95% CI, 1.34-5.40); this differed from the nonsignificant hazard found at Johns Hopkins and Fred Hutch for the same covariate.

#### Fred Hutchinson

At Fred Hutch, 110 patients and 33 events were analyzed. Prior treatment was associated with higher hazard of conversion to next-line treatment or death (HR, 5.27; 95% CI, 2.41-11.53); this differed from the increased but not significant higher hazard at both Johns Hopkins and Dana-Farber.

### 3.4 Federated results

We next evaluated the likelihood of having an event after IDHi initiation (death, chemotherapy, radiation therapy, surgery) and the time to event in the cohort. The estimated probabilities of remaining free of next-line therapy or death at 12 and 18 months following IDHi initiation were 86.5% (95% CI, 82.6-89.6) and 68.0% (95% CI, 61.8-73.4), respectively. The Kaplan-Meier survival curve for the time-to-event analysis is provided in **Figure 4**.

In the combined analysis, an abnormal ALT or AST lab value within the first 2 weeks to 4 months of treatment with IDHi was associated with a higher hazard of conversion to next-line therapy (HR, 1.64; 95% CI, 1.02-2.65), as was prior treatment (HR, 2.32; 95% CI, 1.56-3.47). Age, BMI, and sex were not significantly associated with duration of treatment.

Relative to local models, federated confidence intervals were narrow for all predictors, as seen in **Figure 3**. Directional discordance was observed across individual institutions for age, abnormal lab value, and BMI.

**Figure 3.**
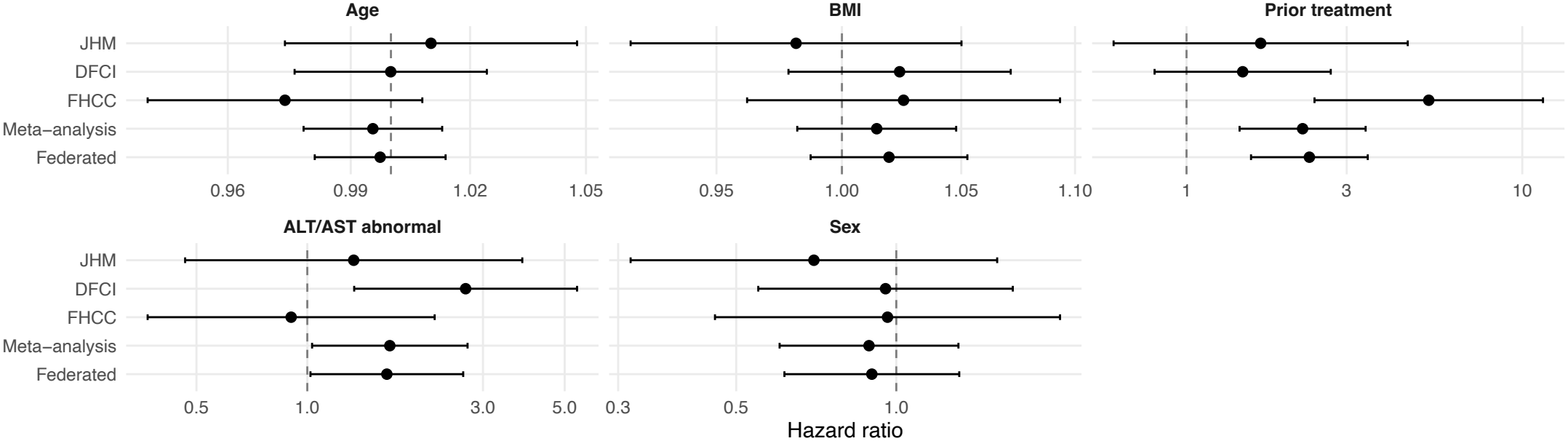
Comparison of local, federated, and meta-analytic Cox PH regression estimates. Adjusted hazard ratios and corresponding 95% confidence intervals for factors associated with time to next-line therapy or death following IDHi initiation are shown for both federated and meta-analytic estimation approaches as well as individual institution-specific estimates. The vertical line indicates a hazard ratio of 1, or equivalently, no change in hazard. Exact point estimate values and 95% confidence intervals are provided in **Appendix Table A4**. Abbreviations: BMI, body mass index; FHCC, Fred Hutchinson Cancer Center; DFCI, Dana-Farber Cancer Institute; JHM, Johns Hopkins Medicine.

**Figure 4.**
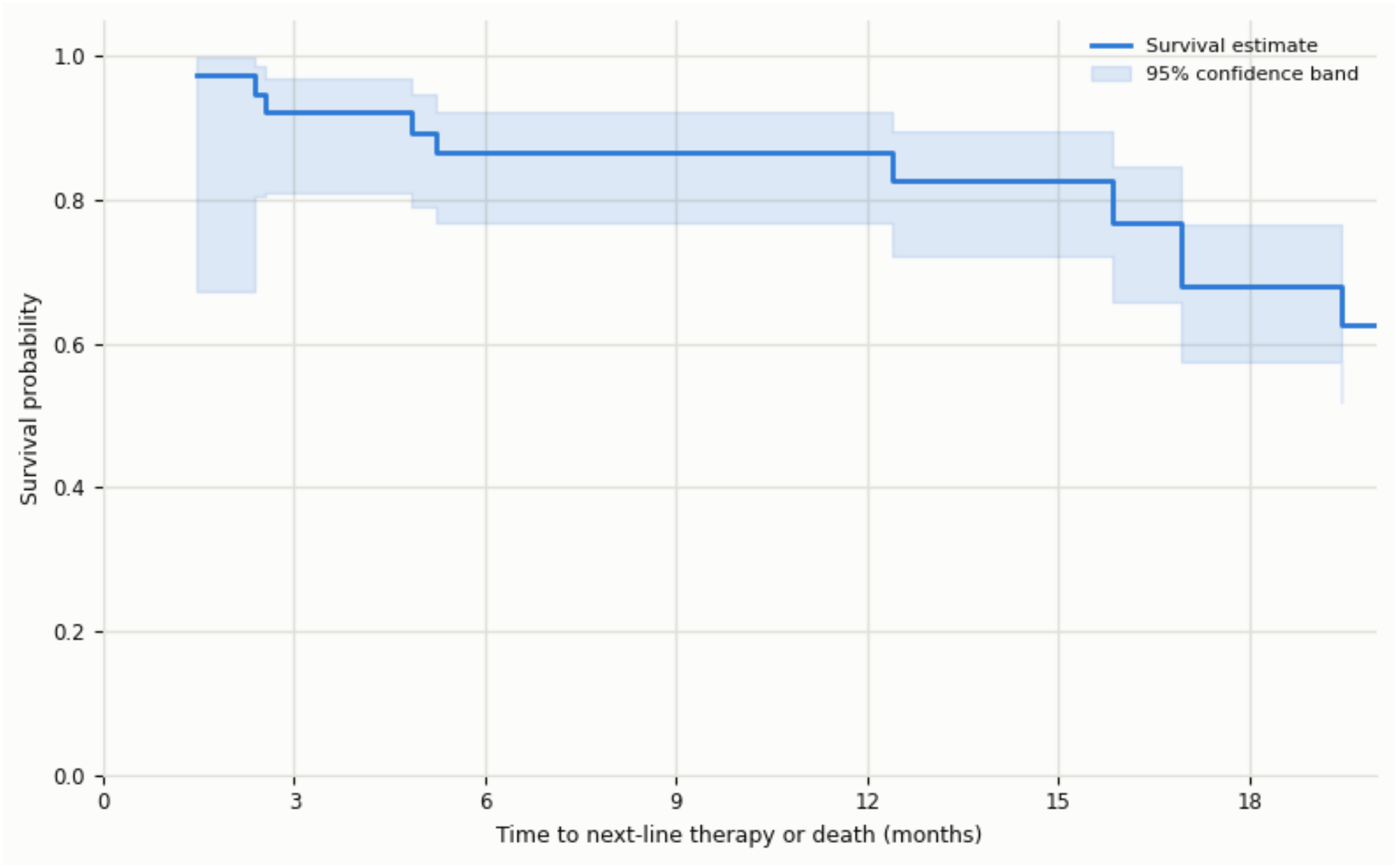
Federated Kaplan-Meier estimates of event-free survival following IDHi treatment initiation. Survival probabilities of remaining free from next-line therapy or death are presented among patients receiving IDHi therapy across the three institutions. Probabilities were estimated using aggregated institution-level summaries without sharing individual patient data. The shaded region represents the 95% confidence band, and the KM curve is displayed for 18 months following IDHi initiation. Note: A risk table cannot be provided due to suppression of small event counts given patient data privacy protections.

## 4. DISCUSSION

In this three-site proof-of-concept study, we demonstrate that privacy-preserving federated time-to-event regression can be applied to a clinically important and previously understudied question in IDH-mutant glioma. Clinically, we found that the estimated probabilities of remaining free of next-line therapy or death at 12 and 18 months following IDHi initiation were 86.5% (95% CI, 82.6-89.6) and 68.0% (95% CI, 61.8-73.4), respectively. Additionally, we found that both prior treatment and abnormal lab values were associated with increased hazard of conversion to next-line therapy or death. Methodologically, federated analyses across the three cancer centers improved the stability of point estimates and their associated measures of uncertainty relative to institution-specific analyses and aligned well with meta-analytic results.

Estimated probabilities of remaining free of next-line therapy or death at 12 and 18 months after IDHi initiation suggest that real world efficacy of IDHi remains high although lower than in the INDIGO trial. While the INDIGO trial was limited to patients with stable grade 2 disease who had only received prior surgery^28^, this data reflects a pragmatic and more frequently pretreated population. While on the INDIGO trial, the probability of being alive and not receiving the next intervention was still near 90% at 18 months compared to 68% in this dataset^28^.

We observed that prior treatment was associated with increased hazard of presumed disease progression on IDHi leading to conversion to next-line therapy or death. This association may reflect differences in underlying disease characteristics, as patients with prior treatment may have high-grade or enhancing tumors, both of which are potential risk factors for insensitivity to IDHi.^9,10^ However, our de-identified OMOP dataset did not contain radiographic data to assess disease enhancement or pathology reports to determine tumor grade, limiting our ability to assess their influence on sensitivity to IDHi. Additional data limitations included poorer coverage of radiation at two institutions and of surgery at one institution. Moreover, given that pathology reports were not available, we could not account for potential differences in survival between patients with and without 1p19q codeletion. The use of real-world data also presented limitations regarding uncertainty around the completeness and duration of patient follow-up, which may contribute to incomplete event ascertainment and potential informative censoring.

Elevated AST or ALT between 2 weeks and 4 months after IDHi initiation was associated with increased hazard of conversion to next-line therapy or death, which may reflect treatment intolerance and subsequent change of therapy due to hepatoxicity. We were unable to confirm the reason for treatment discontinuation and could not assess how other co-morbidities and poorer baseline performance status may have contributed to this association. Furthermore, laboratory abnormalities were assessed after IDHi initiation, introducing the potential for immortal time bias. Future analyses incorporating time-varying covariates could better characterize the associations of interest.

We used treatment persistence as a proxy endpoint for this analysis given data availability within the CAIA resource. Treatment persistence may reflect effectiveness, tolerability, access, clinician preference, trial availability, and documentation practices rather than disease progression alone. Similarly, treatment escalation is influenced by tumor biology, imaging findings, symptoms, and local practice patterns. Some of these factors, particularly detailed pathology reports and clinical notes, were lacking in CAIA’s structured OMOP data. Practice patterns also differed between institutions with regard to IDHi prescribing and shifted over time, particularly following the results of the INDIGO trial and the FDA approval of vorasidenib for IDH-mutant grade 2 glioma. Given a relatively small patient cohort, we combined ivosidenib and vorasidenib into a single IDHi cohort. Future comparative analyses with richer clinical and pathological data may identify meaningful differences between the two but would require additional methodological considerations beyond a conventional adjusted Cox model.

Despite standardization through data harmonization and preprocessing, site heterogeneity may persist in patient populations and underlying event risk. The federated Cox model implemented in this study assumes a common baseline hazard and common covariate effects across institutions, limiting our ability to account for site-specific heterogeneity. Future extensions of the federated framework could more flexibly accommodate heterogeneous patient cohorts. Additionally, further expansion and standardization of the existing OMOP clinical data across participating institutions would allow for more in-depth investigation after the integration of data elements such as grade, enhancement, radiographic and molecular features. Data modalities such as clinical notes, radiology and pathology whole slide imaging, and genomic testing data would also provide useful clinical context to further study the associations of interest. The use of large language models and other automated data extraction tools could help facilitate the incorporation of these elements into further work.

Our three-site analysis establishes the feasibility of studying IDHi treatment outcomes without centralizing patient-level data and provides an implementation template for expansion across CAIA and addressing more complex questions. Expansion to additional CAIA sites is the key next step for increasing precision, assessing heterogeneity, and evaluating how the observed associations extend to populations outside of the described patient cohorts.

## Data Availability

The patient-level data used in this study are not publicly available due to institutional data governance and patient privacy restrictions. Data remain at the respective participating institutions and were not centrally pooled. All aggregate results supporting the findings of this study are presented in the manuscript and its supplementary materials.

## ACKNOWLEDGEMENTS

We acknowledge the Cancer AI Alliance (CAIA) and its founding members (Dana-Farber Cancer Institute, Fred Hutch Cancer Center, Memorial Sloan Kettering Cancer Center, The Sidney Kimmel Comprehensive Cancer Center and Whiting School of Engineering at Johns Hopkins) for providing the federated learning platform and data resource. We thank Kristen Tomick and Frank Farach (Slalom) for their contributions to project coordination and Mohammad Manzari and Malayna Domingo (Deloitte) for their technical assistance with the federated computing platform.

Databricks Genie Code, a generative artificial intelligence (AI) coding assistant integrated within the Databricks environment, was used to assist with code development and debugging with full review by code developers. ChatGPT (GPT 6 Luna) by OpenAI was used to assist in manuscript formatting review, word flow, and language editing with review and final approval by the authors.

## Prior Presentations

A poster presentation of an earlier version of this work was given by Fernanda Montoya during the 2026 Society for Neuro-Oncology Annual Meeting.

## Funding Acknowledgements

This work was supported by the Sidney Kimmel Comprehensive Cancer Center Core Grant (NIH/NCI P30CA006973), the Ben and Catherine Ivy Foundation Emerging Leader Award (Karisa C. Schreck), grant UM1-CA-137443 (Karisa C. Schreck), the V Foundation for Cancer Research (Srinivasan Yegnasubramanian), the ACS Clinician Scientist Development Grant ASTRO-CSDG-23-1141070-01-CSCT (Sara J. Hardy) and the Commonwealth Foundation (Srinivasan Yegnasubramanian).

## Conflict of Interest Disclosure Statement

Rifaquat Rahman reports consulting for Servier, St. Lucia Consulting, Telix, and the National Brain Tumor Society. Srinivasan Yegnasubramanian reports grants from the NIH/NCI and the Commonwealth Foundation during the conduct of the study. Outside the submitted work, Srinivasan Yegnasubramanian reports grants from Janssen and Celgene/Bristol Myers Squibb, other support from Brahm Astra Therapeutics and Digital Harmonic, and grants and personal fees from Cepheid. Karisa C. Schreck reports receiving honoraria from EMD Serrano, Springworks Therapeutics, Nuvectis, DayOne, and Nurix; serves on a data safety and monitoring board for Advarra; and receiving research funding from Fore Biotherapeutics, Lantern Biopharma, Novartis, and Springworks Therapeutics. No other potential conflicts of interest were reported.

## APPENDIX

**Table A1.**
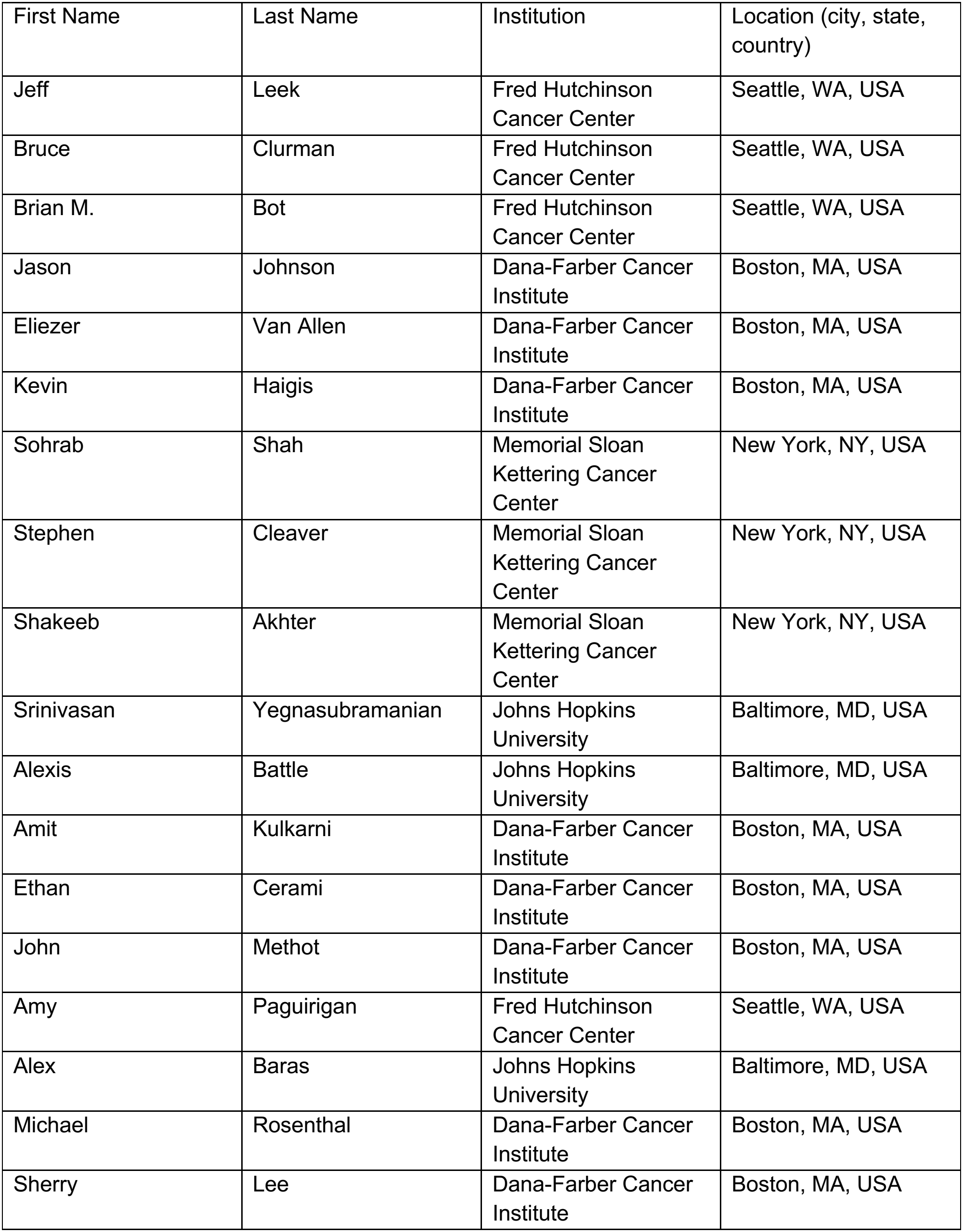
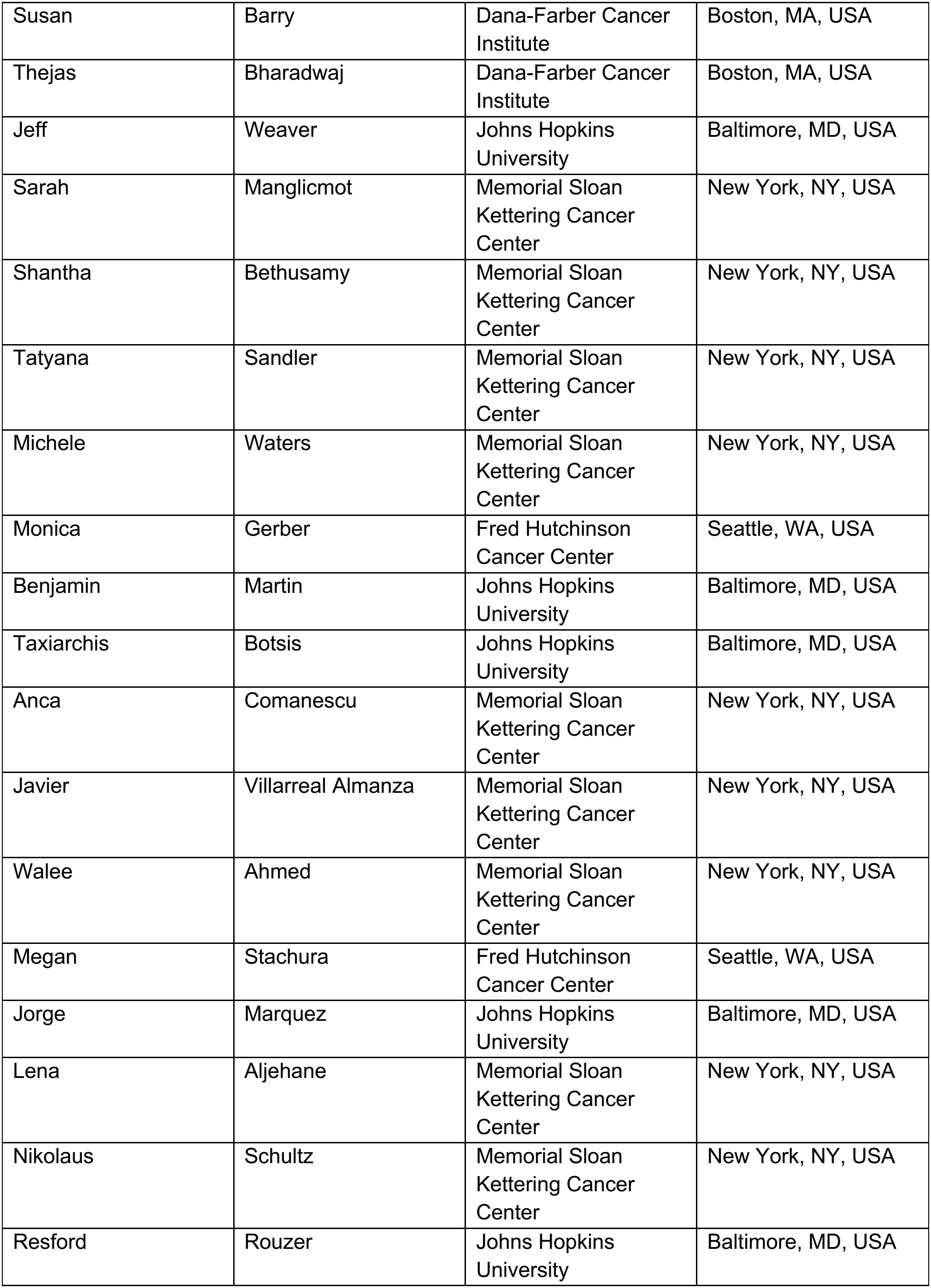
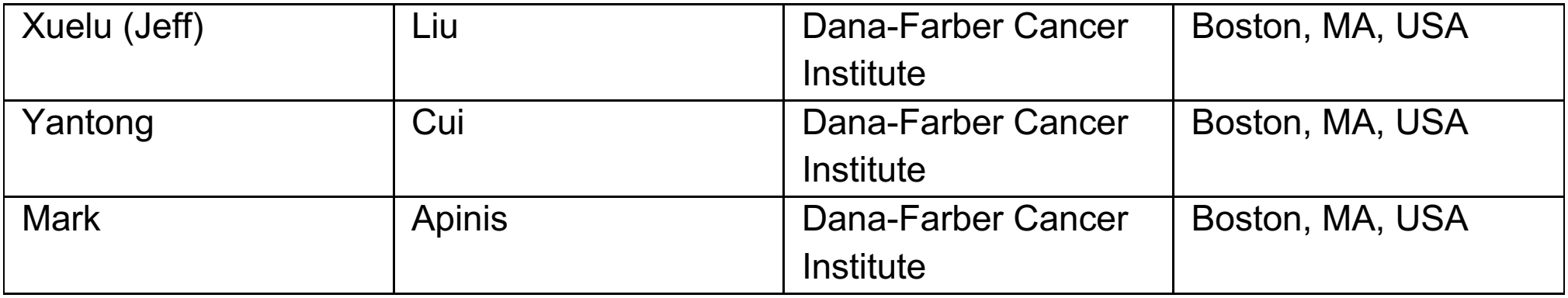
Cancer AI Alliance (CAIA) Group Consortium.

| First Name | Last Name | Institution | Location (city, state, country) |
|---|---|---|---|
| Jeff | Leek | Fred Hutchinson Cancer Center | Seattle, WA, USA |
| Bruce | Clurman | Fred Hutchinson Cancer Center | Seattle, WA, USA |
| Brian M. | Bot | Fred Hutchinson Cancer Center | Seattle, WA, USA |
| Jason | Johnson | Dana-Farber Cancer Institute | Boston, MA, USA |
| Eliezer | Van Allen | Dana-Farber Cancer Institute | Boston, MA, USA |
| Kevin | Haigis | Dana-Farber Cancer Institute | Boston, MA, USA |
| Sohrab | Shah | Memorial Sloan Kettering Cancer Center | New York, NY, USA |
| Stephen | Cleaver | Memorial Sloan Kettering Cancer Center | New York, NY, USA |
| Shakeeb | Akhter | Memorial Sloan Kettering Cancer Center | New York, NY, USA |
| Srinivasan | Yegnasubramanian | Johns Hopkins University | Baltimore, MD, USA |
| Alexis | Battle | Johns Hopkins University | Baltimore, MD, USA |
| Amit | Kulkarni | Dana-Farber Cancer Institute | Boston, MA, USA |
| Ethan | Cerami | Dana-Farber Cancer Institute | Boston, MA, USA |
| John | Methot | Dana-Farber Cancer Institute | Boston, MA, USA |
| Amy | Paguirigan | Fred Hutchinson Cancer Center | Seattle, WA, USA |
| Alex | Baras | Johns Hopkins University | Baltimore, MD, USA |
| Michael | Rosenthal | Dana-Farber Cancer Institute | Boston, MA, USA |
| Sherry | Lee | Dana-Farber Cancer Institute | Boston, MA, USA |
| Susan | Barry | Dana-Farber Cancer Institute | Boston, MA, USA |
| Thejas | Bharadwaj | Dana-Farber Cancer Institute | Boston, MA, USA |
| Jeff | Weaver | Johns Hopkins University | Baltimore, MD, USA |
| Sarah | Manglicmot | Memorial Sloan Kettering Cancer Center | New York, NY, USA |
| Shantha | Bethusamy | Memorial Sloan Kettering Cancer Center | New York, NY, USA |
| Tatyana | Sandler | Memorial Sloan Kettering Cancer Center | New York, NY, USA |
| Michele | Waters | Memorial Sloan Kettering Cancer Center | New York, NY, USA |
| Monica | Gerber | Fred Hutchinson Cancer Center | Seattle, WA, USA |
| Benjamin | Martin | Johns Hopkins University | Baltimore, MD, USA |
| Taxiarchis | Botsis | Johns Hopkins University | Baltimore, MD, USA |
| Anca | Comanescu | Memorial Sloan Kettering Cancer Center | New York, NY, USA |
| Javier | Villarreal Almanza | Memorial Sloan Kettering Cancer Center | New York, NY, USA |
| Walee | Ahmed | Memorial Sloan Kettering Cancer Center | New York, NY, USA |
| Megan | Stachura | Fred Hutchinson Cancer Center | Seattle, WA, USA |
| Jorge | Marquez | Johns Hopkins University | Baltimore, MD, USA |
| Lena | Aljehane | Memorial Sloan Kettering Cancer Center | New York, NY, USA |
| Nikolaus | Schultz | Memorial Sloan Kettering Cancer Center | New York, NY, USA |
| Resford | Rouzer | Johns Hopkins University | Baltimore, MD, USA |
| Xuelu (Jeff) | Liu | Dana-Farber Cancer Institute | Boston, MA, USA |
| Yantong | Cui | Dana-Farber Cancer Institute | Boston, MA, USA |
| Mark | Apinis | Dana-Farber Cancer Institute | Boston, MA, USA |

**Table A2.** List of OMOP concept sets used to identify cohort eligibility.

| Concept Name | OMOP Concept ID | Vocabulary | Includes Descendants? |
|---|---|---|---|
| Malignant neoplasm of brain | 443588 | SNOMED | Yes |
| Ivosidenib | 1560123 | RxNorm | Yes |
| Vorasidenib | 1735000 | RxNorm | Yes |

Note: Concept sets included the specified OMOP concept ID and all valid concept descendants.
Abbreviations: OMOP, Observational Medical Outcomes Partnership; SNOMED, Systematized Nomenclature of Medicine.

**Table A3.** List of OMOP concept sets used to define cohort event criteria and clinical covariates.

| Concept Name | OMOP Concept ID | OMOP Data Source |
|---|---|---|
| Chemotherapy | 783898, 995001, 1341149, 1341209, 1341210, 1351779, 1351781, 1351802, 1391846, 1391847, 1391848, 1391849, 1391874, 1391875, 1592862, 1593009, 1593013, 1593014, 1830748, 1971126, 2012750, 2028436, 2028437, 2028438, 2029597, 2029644, 2029645, 2032155, 2032156, 2032157, 2032159, 2032160, 2032161, 2924783, 2924784, 2924799, 2924805, 2924806, 2924807, 2924808, 2924809, 2924810, 2924811, 2924812, 2924813, 2924814, 2924815, 2924816, 2924817, 2924818, 2924819, 2924820, 19007240, 19007261, 19007387, 19033492, 19033493, 19033494, 19035932, 19048257, 19068335, 19081615, 19082374, 19086192, 19100145, 19116194, 19116195, 19116219, 19118201, 19118202, 19118203, 19125744, 19125745, 19125746, 19126408, 19126409, 19126410, 19129287, 19129288, 21023946, 21024645, 21033725, 21033726, 21033727, 21033728, 21034376, 21034377, 21037839, 21037840, 21038526, 21043621, 21043622, 21047683, 21048325, 21048326, 21053423, 21053428, 21053429, 21053430, 21053432, 21054054, 21057481, 21057482, 21058092, 21063269, 21063271, 21063277, 21063278, 21063925, 21064542, 21067323, 21068017, 21068018, 21068216, 21073147, 21073148, 21082852, 21082853, 21082856, 21082857, 21092621, 21092623, 21092628, 21096721, 21097394, 21102514, 21102515, 21103813, 21106566, 21112323, 21112324, 21112328, 21113036, 21116344, 21122003, 21122004, 21122634, 21126063, 21126732, 21126918, 21127576, 21131787, 21131788, 21131789, 21131790, 21135928, 21136623, 21136809, 21141740, 21141741, 21141742, 21141745, 21141746, 21141747, 21142396, 21143019, 21145790, 21146463, 21151577, 21151578, 21152267, 21152911, 21155976, 21161474, 21161475, 21161481, 21162795, 21165568, 21166209, 21166383, 21171256, 21171258, 21171261, 21171262, 21171263, 21171909, 21171910, 35130260, 35151114, 35153038, 35407907, 35408069, 35410151, 35410822, 35411787, 35412395, 35412727, 35606643, 35606644, 35606645, 35606646, 35776163, 35776438, 35776718, 35776839, 35777278, 35777279, 35777688, 35777869, 35778155, 35778156, 35778357, 35778640, 35778641, 35778770, 35778894, 35779157, 35779289, 35779290, 35780335, 35781360, 35831062, 35866143, 35867245, 35867246, 35867490, 36035741, 36219111, 36219112, 36223692, 36223693, 36230971, 36230972, 36231564, 36231565, 36231674, 36231675, 36232306, 36232307, 36232308, 36237006, 36237007, 36243441, 36246920, 36246921, 36258696, 36258826, 36258924, 36259001, 36260896, 36270156, 36272674, 36275273, 36277731, 36278002, 36278282, 36278359, 36781250, 36781251, 36781252, 36781253, 36781254, 36781590, 36781591, 36781592, 36781593, 36781594, 36783331, 36783332, 36783333, 36783334, 36809994, 36810012, 36885486, 36887146, 36891916, 36892611, 36894649, 36921713, 36933232, 36934066, 36938881, 36941961, 36949809, 36961131, 36962003, 37593140, 37593380, 40000680, 40000681, 40000682, 40074661, 40074662, 40074663, 40169197, 40169257, 40712151, 40713255, 40713256, 40713257, 40713258, 40715913, 40715914, 40715915, 40715916, 40717076, 40717077, 40717078, 40717079, 40717080, 40717081, 40717082, 40717083, 40717084, 40717085, 40717086, 40717087, 40717806, 40717807, 40717808, 40717809, 40717810, 40717811, 40717812, 40717813, 40717814, 40717815, 40717816, 40717817, 40717818, 40717819, 40717820, 40717821, 40717822, 40717823, 40717862, 40730995, 40730996, 40730997, 40827822, 40827824, 40828594, 40839914, 40851570, 40859081, 40871050, 40871051, 40875189, 40882851, 40882853, 40890390, 40902064, 40906089, 40913807, 40913808, 40921366, 40922159, 40933263, 40933264, 40933266, 40945118, 40952538, 40964480, 40964481, 40968529, 40976107, 40976109, 40982592, 40983683, 40995775, 40995776, 40995777, 41007450, 41007451, 41007452, 41014909, 41015650, 41020858, 41026837, 41030900, 41030901, 41038519, 41039368, 41040954, 41046083, 41046861, 41057987, 41061987, 41069788, 41069790, 41070658, 41081627, 41083645, 41083646, 41084102, 41089552, 41089553, 41089555, 41093654, 41109682, 41120774, 41124824, 41124825, 41133445, 41144460, 41163928, 41163929, 41163931, 41183395, 41183396, 41184692, 41195251, 41195252, 41196114, 41196115, 41202845, 41227188, 41227189, 41233889, 41233890, 41233892, 41245644, 41245645, 41249698, 41249699, 41257157, 41257983, 41264665, 41268863, 41272080, 41276621, 41276623, 41276624, 41280488, 41280489, 41280490, 41288220, 41288221, 41288222, 41288223, 41296560, 41307697, 41319655, 41319656, 41320443, 41321994, 41327428, 41327473, 41327690, 41327691, 41327692, 41327693, 41327694, 41328351, 41328352, 41328353, 41328354, 41328355, 41328640, 41328985, 41329490, 41329679, 41329680, 41329681, 41329682, 41329683, 41330157, 41330333, 41330604, 41330966, 41330967, 41331644, 41331645, 41331646, 41331937, 41332312, 41332313, 41332804, 41332805, 41332806, 41332995, 41334366, 41334367, 41334863, 41335026, 41335027, 41335028, 41335531, 41335532, 41335728, 41336023, 41336399, 41336855, 41337032, 41337692, 41337693, 41337694, 41337695, 41338239, 41338265, 41338421, 41338805, 41338983, 41338984, 41338985, 41339340, 41339501, 41339888, 41339889, 41340066, 41340067, 41340427, 41340572, 41340573, 41340574, 41340575, 41340838, 41340941, 41340942, 41341106, 41341107, 41341108, 41341109, 41341110, 41341430, 41341581, 41341582, 41341936, 41342098, 41342099, 41342100, 41342680, 41342941, 41342942, 41343191, 41343712, 41343713, 41343964, 41344066, 41344221, 41344222, 41344223, 41344498, 41344799, 41344800, 41344801, 41345035, 41345303, 41345304, 41345836, 41346199, 41346356, 41346357, 41354404, 41355437, 41358879, 41359944, 41361245, 41362044, 41362326, 41365241, 41366523, 41366793, 41367510, 41369547, 41369823, 41372109, 41372825, 41372826, 42657710, 42658162, 42658205, 42874139, 42874140, 42921888, 42921889, 42922339, 42922340, 42934053, 42934054, 42934055, 42934056, 42934057, 42934058, 43028551, 43035339, 43035343, 43038744, 43136258, 43136259, 43139070, 43141582, 43147172, 43147173, 43147174, 43147175, 43149995, 43149996, 43158369, 43158374, 43161199, 43162463, 43163780, 43169241, 43169242, 43172129, 43174633, 43174634, 43174773, 43180324, 43180325, 43180331, 43185643, 43191202, 43191203, 43191207, 43196461, 43196462, 43196607, 43202280, 43202282, 43207543, 43213086, 43215968, 43257678, 43257679, 43257688, 43263071, 43263072, 43263077, 43263078, 43264232, 43268582, 43268587, 43268588, 43269716, 43269826, 43274095, 43274096, 43274105, 43275187, 43275188, 43275258, 43275365, 43279436, 43279437, 43279438, 43279439, 43279446, 43279447, 43279449, 43280496, 43280706, 43280707, 43284868, 43284869, 43284870, 43284871, 43284872, 43285968, 43285969, 43290267, 43290270, 43290277, 43290278, 43290279, 43290280, 43291423, 43291424, 43291534, 43295697, 43295708, 43295709, 43296828, 43296829, 43296936, 43514950, 43515620, 43516161, 43516567, 43516568, 43517395, 43588469, 43624335, 43626040, 43627338, 43642628, 43644258, 43644259, 43645000, 43660755, 43660756, 43662314, 43662315, 43678730, 43678735, 43698194, 43698195, 43699000, 43715960, 43715961, 43717235, 43732476, 43734913, 43750415, 43750416, 43750417, 43752745, 43753258, 43764718, 43765681, 43768395, 43770798, 43787866, 43789145, 43804404, 43805910, 43822488, 43822493, 43824040, 43824868, 43824869, 43824870, 43824872, 43840574, 43858688, 43858691, 43861117, 44027747, 44027748, 44027749, 44027750, 44033694, 44033695, 44036027, 44040746, 44050181, 44059740, 44066787, 44072569, 44074871, 44074874, 44085447, 44087734, 44087735, 44087740, 44092490, 44096796, 44100764, 44101180, 44101786, 44124426, 44124428, 44126751, 44126753, 44127762, 44189629, 44190526, 45774919, 45774920, 45774921, 45774922, 45774923, 45774924, 45774925 | Drug Exposure |
| Radiation | 2211837, 2211839, 46257658, 45889576, 46257523, 2211847, 46257522, 2211846, 2211845, 46257423, 45889179, 2211852, 46257457, 2211891, 46257625, 46257688, 46257736, 2211872, 2211840, 2211896, 45889027, 2211897, 45888785, 2211894, 2211893, 2211892, 42742550, 42742549, 42742551, 2211841, 2211842, 2211843, 45888077, 40756993, 45888139, 45889577, 2211885, 2211884, 2211883, 2211882, 2211877, 45888117, 709746, 46257605, 724946, 926905, 2211867, 2211863, 2211859, 45888654, 2211865, 2211866, 2211864, 45887630, 2211869, 2211870, 2211868, 45890192, 45888212, 2211855, 2211854, 2211858, 45887884, 2211876, 45890324, 2211902, 2211903, 2211904, 42628728, 42628030, 42628064, 42628642, 42628471, 42628483, 42628029, 2211895, 2211848, 2211844, 2211880, 2211873, 2211856, 2211879, 45890445, 2211878, 2211905, 46257612, 46257422, 46257728, 45890006, 2211871, 45888784, 2211851, 2211850, 2211849, 2211907, 2211881 | Procedure Occurrence |
| Stereotactic Radiosurgery | 2110553, 40487080, 2617415, 2617416, 2617336, 44782118, 2007502, 2617328, 44782108, 2007503, 45888212, 2211855, 2211854, 40486081, 2211856, 2211879, 40487927, 4272349, 44809455, 2790391, 2792333, 2791922, 2792327, 2791400, 2793512, 2792111, 2791309, 2791312, 2790070, 2789810, 2790388, 2790282, 2791071, 2790285, 2790864, 2793447, 2790858, 2792384, 2791397, 2793665, 2790385, 2790870, 2792339, 2790867, 2793506, 2793671, 2792686, 2791394, 2790273, 2790279, 2793453, 2793677, 2792324, 2793450, 2793802, 2791599, 2792122, 2790394, 2792336, 2791318, 2793674, 2791919, 2791916, 2790276, 2789872, 2791074, 2792689, 2793459, 2793462, 2793668, 2791315, 2792117, 2790861, 2789875, 2792330, 2792114, 2792125, 2793456, 2790067, 2793509, 2793515, 2789813, 2790389, 2792331, 2791920, 2792326, 2791398, 2793510, 2792109, 2791307, 2791310, 2790068, 2793803, 2790386, 2790280, 2790871, 2790283, 2790862, 2793445, 2790856, 2792382, 2791395, 2793463, 2790384, 2790869, 2792338, 2790866, 2793505, 2793670, 2792685, 2791393, 2790072, 2790278, 2793452, 2793676, 2792119, 2793449, 2793801, 2791598, 2792121, 2790393, 2792335, 2791317, 2793673, 2791918, 2791915, 2790275, 2789871, 2791073, 2792688, 2793458, 2793461, 2793667, 2791314, 2792116, 2790860, 2789874, 2792329, 2792112, 2792124, 2793455, 2790066, 2793508, 2793514, 2789812, 45890445, 2211878, 4021989, 45889286, 2110551, 2110549, 2110727, 2110552, 2110550, 2110728, 43021517, 4323896, 4045956, 4045958, 4045957, 4048947, 2007504 | Procedure Occurrence |
| Surgery – Biopsy or Craniotomy | 2110408, 2110451, 2110449, 2110450, 2110452, 2110427, 2110426, 2110418, 2110417, 4261385, 2110455, 2110456, 45889415, 2110446, 2110444, 2110445, 2110447, 2110468, 2110541, 2110542 | Procedure Occurrence |
| ALT | 3045928, 3004056, 46235106, 3000784, 36032251, 3028946, 40757622, 40757623, 3015912, 3006923, 3027388, 3005755, 46236949, 4146380, 3052018, 1761617, 44810789, 4095055, 4018041, 44806062, 4190899, 44788835 | Measurement |
| AST | 4019456, 3042781, 3023488, 3003792, 3000477, 36031681, 3026390, 3025649, 3024515, 3011732, 3005435, 3013721, 36305398, 3037081, 3024746, 3012169, 3046412, 3010587, 4263457, 44810795, 44806062, 4094595, 4197974 | Measurement |
| BMI | 3038553 | Measurement |

Note: Patient characteristics of age, sex, and race were obtained from the OMOP PERSON table, and death status was ascertained using the OMOP DEATH table. These variables were derived directly from fields in these tables and did not require concept sets. Abbreviations: OMOP, Observational Medical Outcomes Partnership; ALT, alanine aminotransferase; AST, aspartate aminotransferase; BMI, body mass index.

**Table A4.** Point estimates and 95% confidence intervals for hazard ratios.

| **Covariate** | **Site-Specific Estimates (95% Confidence Interval)** |  |  | **Combined Estimates (n = 407)** |  |
| Site | Johns Hopkins (n = 122) | Dana-Farber (n = 175) | Fred Hutch (n = 110) | Meta-analysis | Federated |
|---|---|---|---|---|---|
| Age (per year) | 1.01 (0.97, 1.05) | 1.00 (0.98, 1.02) | 0.97 (0.94, 1.01) | 1.00 (0.98, 1.01) | 1.00 (0.98, 1.01) |
| BMI (per kg/m<sup>2</sup>) | 0.98 (0.92, 1.05) | 1.02 (0.98, 1.07) | 1.03 (0.96, 1.09) | 1.01 (0.98, 1.05) | 1.02 (0.99, 1.05) |
| Sex (Reference: Female sex) | 0.70 (0.32, 1.55) | 0.95 (0.55, 1.66) | 0.96 (0.46, 2.03) | 0.89 (0.60, 1.31) | 0.90 (0.62, 1.31) |
| Prior Treatment (Reference: No prior treatment) | 1.66 (0.61, 4.56) | 1.47 (0.80, 2.69) | 5.27 (2.41, 11.53) | 2.22 (1.44, 3.42) | 2.32 (1.56, 3.47) |
| Abnormal Lab (Reference: No abnormal lab) | 1.34 (0.47, 3.84) | 2.69 (1.34, 5.40) | 0.90 (0.37, 2.22) | 1.68 (1.03, 2.72) | 1.64 (1.02, 2.65) |

**Figure A1.**
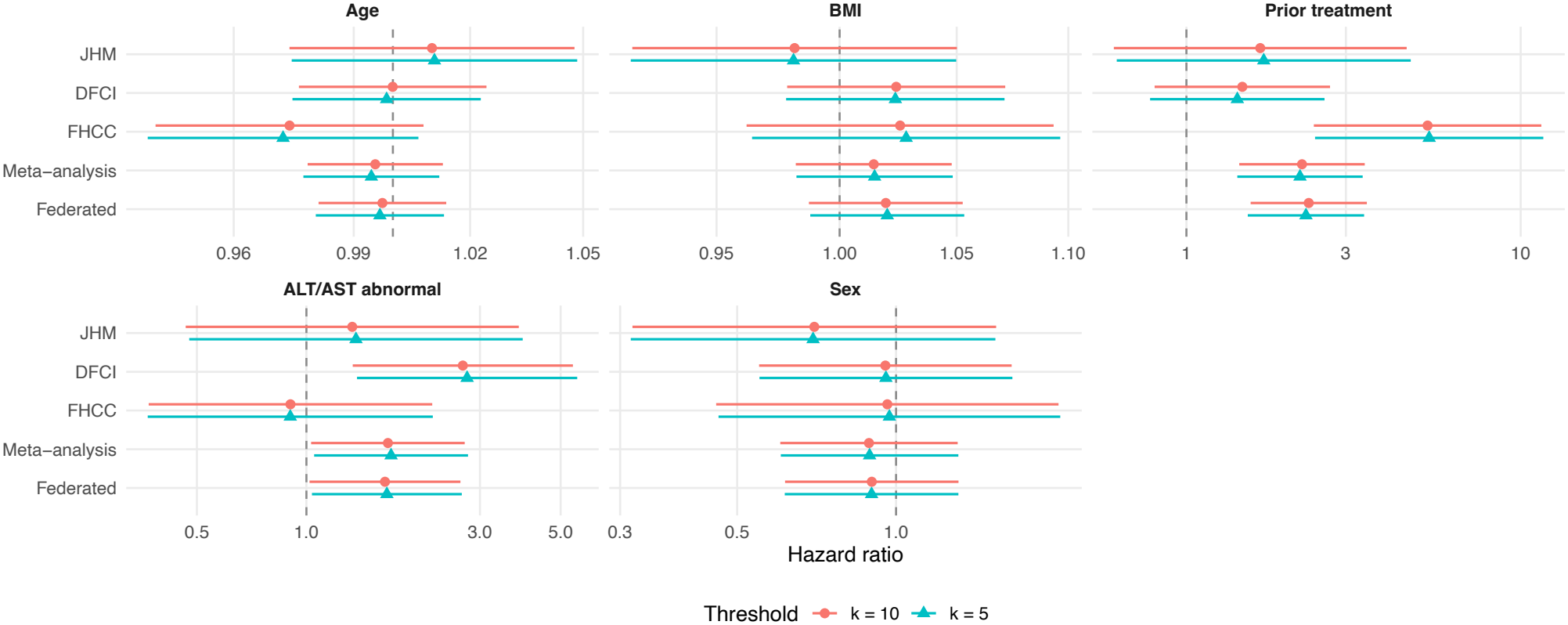
Comparison of sensitivity to k-anonymity threshold for Cox Proportional Hazards regression model coefficients. Abbreviations: BMI, body mass index; ALT, alanine aminotransferase; AST, aspartate aminotransferase; FHCC, Fred Hutchinson Cancer Center; DFCI, Dana-Farber Cancer Institute; JHM, Johns Hopkins Medicine.

## Notes

### Author Declarations

The Institutional Review Board of Johns Hopkins University gave ethical approval for this work. The Institutional Review Board of Dana-Farber Cancer Institute gave ethical approval for this work. The Institutional Review Board of Fred Hutchinson Cancer Center gave ethical approval for this work.

## REFERENCES

1. Yan H, Parsons DW, Jin G, et al: *IDH1* and *IDH2* Mutations in Gliomas. N Engl J Med 360:765–773, 2009

2. Louis DN, Perry A, Wesseling P, et al: The 2021 WHO Classification of Tumors of the Central Nervous System: a summary. Neuro-Oncology 23:1231–1251, 2021

3. Dang L, White DW, Gross S, et al: Cancer-associated IDH1 mutations produce 2-hydroxyglutarate. Nature 462:739–744, 2009

4. Rohle D, Popovici-Muller J, Palaskas N, et al: An Inhibitor of Mutant IDH1 Delays Growth and Promotes Differentiation of Glioma Cells. Science 340:626–630, 2013

5. Mellinghoff IK, Penas-Prado M, Peters KB, et al: Vorasidenib, a Dual Inhibitor of Mutant IDH1/2, in Recurrent or Progressive Glioma; Results of a First-in-Human Phase I Trial. Clinical Cancer Research 27:4491–4499, 2021

6. Cloughesy TF, Mendez J, Yust-Katz S, et al: Vorasidenib in IDH1-mutant or IDH2-mutant low-grade glioma (INDIGO): secondary and exploratory endpoints from a randomised, double-blind, placebo-controlled, phase 3 trial. Lancet Oncol 26:1665–75, 2025

7. Schaff LR, Ioannou M, Geurts M, et al: State of the Art in Low-Grade Glioma Management: Insights From Isocitrate Dehydrogenase and Beyond. Am Soc Clin Oncol Educ Book 44:e431450, 2024

8. Miller JJ, Gonzalez Castro LN, McBrayer S, et al: Isocitrate dehydrogenase (IDH) mutant gliomas: A Society for Neuro-Oncology (SNO) consensus review on diagnosis, management, and future directions. Neuro-Oncology 25:4–25, 2023

9. Mellinghoff IK, Ellingson BM, Touat M, et al: Ivosidenib in Isocitrate Dehydrogenase 1 *–* Mutated Advanced Glioma. JCO 38:3398–3406, 2020

10. Mellinghoff IK, Lu M, Wen PY, et al: Vorasidenib and ivosidenib in IDH1-mutant low-grade glioma: a randomized, perioperative phase 1 trial. Nat Med 29:615–622, 2023

11. Nakhate V, Lasica AB, Aker L, et al: Prognostic significance of contrast enhancement in newly diagnosed grade 2 IDH-mutant glioma. Neuro-Oncology noag262, 2026

12. Sherman RE, Anderson SA, Dal Pan GJ, et al: Real-World Evidence — What Is It and What Can It Tell Us? N Engl J Med 375:2293–2297, 2016

13. Al-Sahab B, Leviton A, Loddenkemper T, et al: Biases in Electronic Health Records Data for Generating Real-World Evidence: An Overview. J Healthc Inform Res 8:121–139, 2024

14. Friedman CP, Wong AK, Blumenthal D: Achieving a Nationwide Learning Health System [Internet]. Sci Transl Med 2, 2010[cited 2026 Nov 4] Available from: https://www.science.org/doi/10.1126/scitranslmed.3001456

15. Duan R, Luo C, Schuemie MJ, et al: Learning from local to global: An efficient distributed algorithm for modeling time-to-event data. Journal of the American Medical Informatics Association 27:1028–1036, 2020

16. Holmes JH: Privacy, Security, and Patient Engagement: The Changing Health Data Governance Landscape. eGEMs 4:9, 2016

17. Wu Y, Jiang X, Kim J, et al: Grid Binary LOgistic REgression (GLORE): building shared models without sharing data. J Am Med Inform Assoc 19:758–764, 2012

18. Lu C-L, Wang S, Ji Z, et al: WebDISCO: a web service for distributed cox model learning without patient-level data sharing. Journal of the American Medical Informatics Association 22:1212–1219, 2015

19. Duan R, Boland MR, Moore JH, et al: ODAL: A one-shot distributed algorithm to perform logistic regressions on electronic health records data from multiple clinical sites [Internet], in Biocomputing 2019. Kohala Coast, Hawaii, USA, WORLD SCIENTIFIC, 2018, pp 30–41[cited 2026 Nov 4] Available from: https://www.worldscientific.com/doi/abs/10.1142/9789813279827_0004

20. Unlocking the Unlimited Potential of AI for Cancer Research. 2024 https://www.canceralliance.ai/

21. McMahan HB, Moore E, Ramage D, et al: Communication-Efficient Learning of Deep Networks from Decentralized Data. Proceedings of the 20th International Conference on Artificial Intelligence and Statistics (AISTATS 2017). Proceedings of Machine Learning Research. 2017;54:1273–1282. https://proceedings.mlr.press/v54/mcmahan17a.html

22. Overhage JM, Ryan PB, Reich CG, et al: Validation of a common data model for active safety surveillance research. J Am Med Inform Assoc 19:54–60, 2012

23. Observational Health Data Sciences and Informatics: ATLAS (version 2.15.0) [computer software]. https://github.com/OHDSI/Atlas

24. Rubin DB: Multiple Imputation for Nonresponse in Surveys. New York, NY, John Wiley & Sons, 1987

25. Roth HR, et al. NVIDIA FLARE: federated learning from simulation to real-world. arXiv:2210.13291, 2022

26. Rhino Federated Computing. rhino-health Python SDK. https://pypi.org/project/rhino-health/

27. Rhino Federated Computing. Platform documentation. https://docs.rhinofcp.com/

28. Mellinghoff IK, Van Den Bent MJ, Blumenthal DT, et al: Vorasidenib in IDH1- or IDH2-Mutant Low-Grade Glioma. N Engl J Med 389:589–601, 2023

